# From water to warning: A pilot environmental surveillance study for flaviviruses in Victoria, Australia

**DOI:** 10.64898/2026.12.20.26370922

**Authors:** Mitchell Batty, Rachel Evans, Helen Lescecen, Macy Chirambo, Xin Fang, Kathryn B. McNamara, Nyil Khwaja, Harriet V.J. Kulich, Thomas Tran, Sultan Asad, Yano Yoga, Kathy Jackson, Nectaria Tzimourtas, Christian McGrath, Peter T Mee, Chuan Kok Lim, Peter J Neville

## Abstract

The flavivirus surveillance landscape in the Australian context was reshaped following the unexpected emergence of Japanese encephalitis virus (JEV) in southeastern temperate regions in 2022. Natural waterbodies are shared by mosquito vectors and vertebrate hosts and may provide opportunities for viral material to accumulate in the environment. Environmental sampling has shown promise for other zoonotic pathogens, however its potential value for clinically significant flaviviruses like JEV and Murray Valley encephalitis virus (MVEV) remains unclear. We established a pilot program to investigate the feasibility of detecting JEV and MVEV molecular signals in natural environmental waterways during the 2024–2025 Victorian mosquito season. In this longitudinal study, water samples from 19 locations across seven local government authorities were analysed using real-time semi-quantitative PCR (RT-qPCR). Samples were collected using passive samplers deployed for 24 hours, 3 days, and 7 days, as well as surface water skim samples. Results were interpreted alongside mosquito, piggery and human surveillance data. JEV NS1 RT-qPCR amplification was observed in 23 of the 537 water samples tested (Cq values ranging from 34.5 to 44.9). MVEV RT-qPCR amplification was observed in four samples, with Cq values ranging from 40.5 to 45. Notably, JEV signals arising from environmental waterways were observed before or concurrent with complementary surveillance systems, with the earliest environmental signal preceding the first JEV-positive mosquito trap of the season by five weeks. These findings provide preliminary proof-of-concept for targeted environmental water sampling as a potential complement to established arbovirus surveillance systems and support further investigation of its role within integrated One Health surveillance programs.

## 1. INTRODUCTION

Public-health surveillance for zoonotic pathogens is intrinsically challenging when transmission occurs across wildlife, livestock, vectors and humans, because individual surveillance systems capture only particular components of the transmission cycle. Environmental surveillance offers the possibility of sampling biological signals shed by multiple host species into shared environments, offering access to additional sampling outside of typical surveillance streams for zoonotic pathogens. Although contemporary surveillance of selected pathogens in at-risk populations has increasingly incorporated wastewater-based molecular testing of large contributing populations, its application to low-prevalence zoonotic diseases remain less well characterised, particularly where transmission occurs through complex enzootic systems. Natural waterbodies present a different, and potentially more challenging, surveillance opportunity. They are shared by wildlife, livestock and arthropod vectors, but pathogen inputs may be intermittent or stochastic (Du et al., 2026; Lisovski et al., 2018), highly diluted and stability largely dependent on environmentally conditions (Liu et al., 2024; Sano et al., 2025). Nevertheless, recent research has demonstrated the feasibility of recovering genetic material from waterbodies, with passive sampling of wetlands enabling the recovery of avian influenza virus genomes of sufficient quality for subtype determination (Panzarin et al., 2025; Perlas et al., 2026). Whether this approach can be extended to other zoonotic viruses circulating through complex transmission systems, however, remains unresolved.

Two endemic mosquito-borne flaviviruses in Australia, Japanese encephalitis virus (JEV) and Murray Valley encephalitis virus (MVEV), provide useful candidates for evaluating this approach. Both are maintained through enzootic transmission involving mosquitoes (primarily *Culex annulirostris* (Duncan et al., 2026; Neville et al., 2025)), and vertebrate hosts, with waterbirds and pigs acting as amplifying hosts (Ladreyt et al., 2019; Walsh et al., 2022). Humans and horses are incidental hosts (Mackenzie et al., 2022). MVEV is endemic in Australia’s northern tropical regions, with occasional cases in the south-eastern temperate states when climatic conditions are favourable (Neville et al., 2025), whereas JEV, historically genotypes I and II, caused sporadic infections confined to Australia’s north (Pham et al., 2022). The emergence of JEV genotype IV across temperate southeastern Australia in 2022, was not detected in established mosquito surveillance programs as only endemic mosquito-borne diseases were screened. The event was declared a Communicable Disease Incident of National Significance, resulting in 45 human cases and seven deaths (McGuinness et al., 2023a, 2023b). This was followed by increased MVEV activity across south-eastern Australia in 2023, involving genotypes G1A and G2 (Howard-Jones et al., 2025). Twenty-three cases satisfied the national case definition criteria (Australian Centre for Disease Control, 2022; Howard-Jones et al., 2025), nine of which occurred in Victoria’s Murray–Riverina region. Serological surveys (Heloury et al., 2025; Marsland et al., 2024) and vector surveillance have identified local government areas along Victoria’s northern Murray-Riverina corridor as foci of elevated JEV and MVEV transmission risk. The ongoing circulation of these viruses underscores the need for complementary surveillance systems capable of detecting low-level arbovirus activity across the diverse hosts and environments involved in transmission cycles.

Flavivirus surveillance in Victoria relies primarily on PCR testing of mosquitoes collected through trapping programs; however, these methods focus on a single point of the virus transmission cycle and are dependent on vector abundance. Other Australian jurisdictions use similar mosquito-based surveillance approaches, with some also maintaining sentinel chicken flocks. Although sentinel chickens can provide evidence of virus activity before human disease, they are resource intensive, slower to yield actionable results, and flavivirus serology may be cross-reactive (Pham et al., 2022). Environmental water surveillance offers a potential complementary approach by sampling environments shared by multiple species involved in flavivirus transmission. Freshwater bodies provide drinking sites for migratory birds, mammals, and feral pigs, and serve as mosquito breeding habitats. These shared environments may therefore accumulate viral material from multiple sources and may provide evidence of virus circulation that is not captured by existing surveillance methods. Experimental studies have demonstrated shedding of infectious JEV in tonsillar and oronasal secretions, faeces and urine of infected pigs (Lyons et al., 2018; Park et al., 2021; Ricklin et al., 2016), providing a plausible route for contamination of shared water sources. Evidence from other zoonotic viruses further supports the capacity of natural surface waters to accumulate and retain detectable viral material (Ahrens et al., 2022; Roche et al., 2009).

Environmental sampling has demonstrated potential for detecting a range of zoonotic pathogens (Panzarin et al., 2025); however, it remains uncertain whether clinically significant flaviviruses, including JEV and MVEV, can be identified in natural water systems for public health surveillance. This longitudinal pilot study aimed to determine whether JEV and MVEV nucleic acid could be detected in natural water systems during the Victorian 2024-2025 mosquito breeding season, and whether such detections showed meaningful temporal concordance with established arbovirus surveillance systems. We also explored passive and surface-water sampling approaches to generate preliminary data to inform future surveillance design. Rather than seeking to estimate surveillance sensitivity or formally compare sampling methods, this study was designed to determine whether environmental water could provide complementary and potentially earlier evidence of flavivirus activity within a One Health surveillance framework.

## 2. MATERIALS AND METHODS

### 2.1. Environmental sampling study design

#### 2.1.1. Location selection

Candidate sampling sites were selected based on: (i) accessibility of the sampling location and size of the waterbody indicative of water retention across the sampling period (ii) proximity to historical Victorian mosquito trap locations with JEV and MVEV detections; and (iii) known bird rookeries and congregation sites, representing potential interfaces within the flavivirus transmission cycle. Sites were prioritised by proximity to planned 2024–2025 mosquito trapping locations to maximise operational efficiencies for council staff and to enable comparison with contemporaneous vector data, and ease of access to sites with sustained water availability for the sampling duration (Supplemental data file 1). As this was a pilot surveillance study targeting areas considered at elevated risk of flavivirus activity (Duncan et al., 2026), local councils participating in the Victorian Arbovirus Disease Control Program (VADCP) across high-risk Local Government Authorities (LGAs) were approached by the Department of Health to support sampling, with five councils confirming capacity and participation (including Gannawarra Shire Council, Indigo Shire Council, Mildura Rural City Council, Moira Shire and Swan Hill Rural City Council). Within operational and staffing capacity, a total of 17 primary sites were selected (Supplemental Table 1), consisting of 10 sites for weekly sampling during each sampling round and 7 sites for a one-week intensive sampling period per sampling round. In addition, two alternate sampling sites were accessed during the study when the primary sampling locations became unsuitable due to drying. The selection of sites within the Gannawarra, Loddon and Campaspe LGAs were also informed by the high concentration of Victorian piggeries with historical veterinary cases (Duncan et al., 2026, Yakob et al., 2023).

For sampling conducted by staff at the Arthur Rylah Institute, water samples were collected from sites in two additional LGA’s with confirmed JEV piggery detections from 2022 (Shire of Loddon and Shire of Campaspe), as well as sampling from an overlapping LGA (Gannawarra). An eighth environmental water sampling location was implemented in the Shire of Strathbogie after confirmation of JEV in a piggery located within that LGA during the study period. Staff from nearby Local Councils undertook mosquito trapping in response to the detection and the Arthur Rylah Institute undertook environmental water sampling to provide an opportunity to assess the use of responsive environmental water sampling at the time of a current JEV detection.

#### 2.1.2. Sampling strategy

In this longitudinal sampling study, we used a complementary sampling strategy to increase opportunities for detecting flavivirus nucleic acid in environmental water (Fig. 1). In Victoria, the mosquito breeding season typically spans from October to the following April. Two sampling periods were conducted during the 2024–2025 mosquito breeding season representing the early season (November to December 2024) and mid–late season (February to March 2025). Both sampling periods combined the use of passive sampling and surface water skim samples. Passive samplers provide a time-integrated sample of the surrounding aquatic environment, whilst a skim sample provides a larger defined-volume static sample that can be manipulated in the laboratory to concentrate virus targets in the same way as conventional grab or composite wastewater samples (Akter et al., 2024).

**Figure 1.**
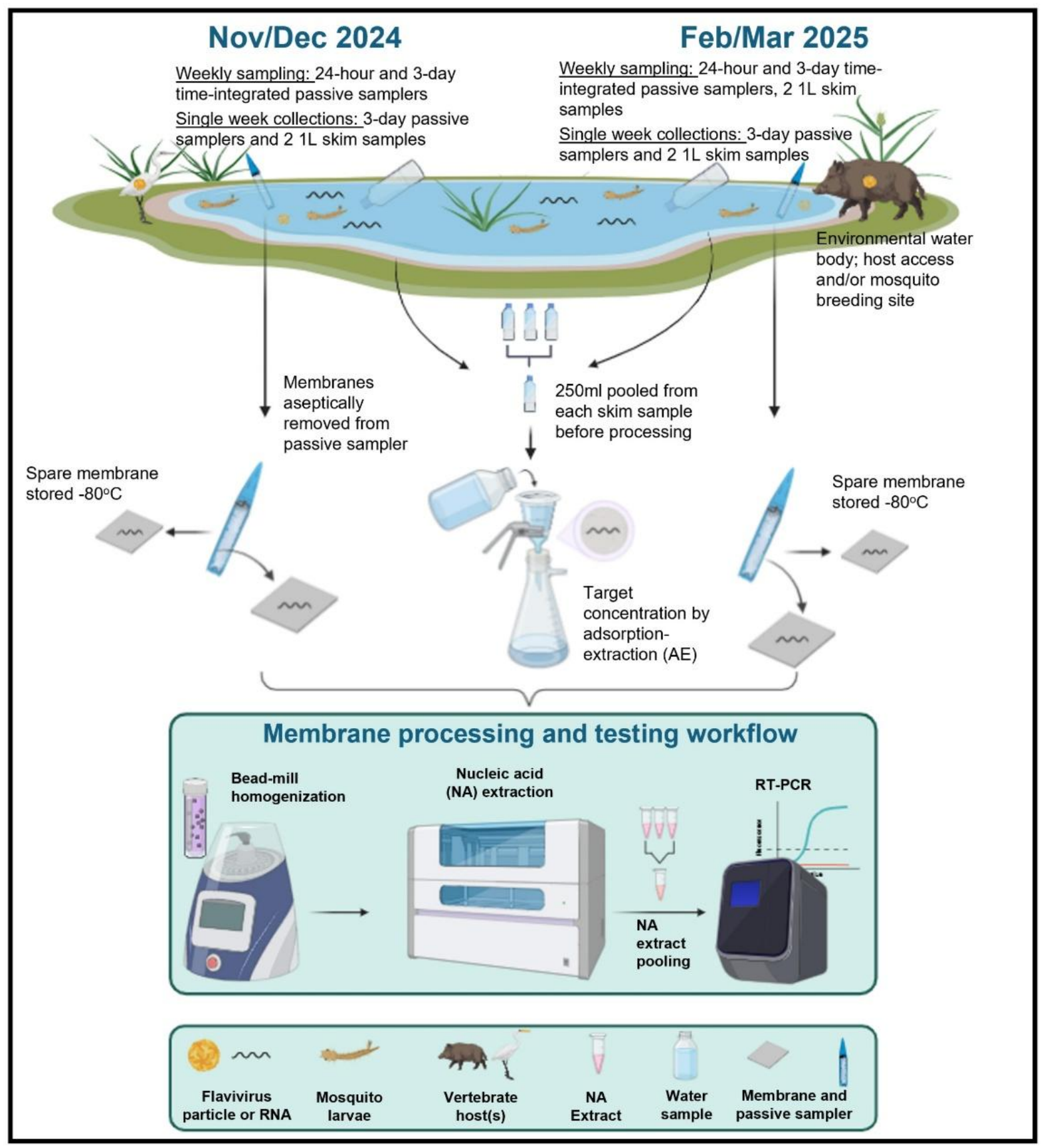
Environmental water sampling schematic. Environmental water collection and testing was conducted across the early (November and December 2024) and mid–late (February and March 2025) mosquito breeding season. Time-integrated passive samplers (elongated blue devices) and/or surface skim samples (bottles) were collected weekly, processed and tested for flavivirus nucleic acid by reverse transcription polymerase chain reaction (RT-PCR). Due to emerging flavivirus activity, two sampling strategies were used across the early and mid-late season.

First, passive sampling was performed using torpedo-style passive samplers (Schang et al., 2021) deployed fully submerged within the water body for incubation periods of 24 hours, 3 days or 7 days, depending on the sampling protocol, to allow accumulation of viral material from the surrounding environment. Surface skim samples were collected from the air-water interface using sterile collection bottles. For each skim sample, two litres (L) of surface water, composed of two 1L samples, were collected by gently skimming each bottle across the water surface. The two 1L samples were treated as a single sample for each sampling location for the purposes of testing and analysis.

During the early-season campaign, two sampling schedules were used to generate preliminary comparative data on different collection approaches within available staffing capacity. For the weekly sampling, a single 24-hour and 7-day passive sampler were sequentially deployed and collected on an alternating basis (e.g., 7-day sampler deployed and a 24-hour sampler collected) to assess whether deployment duration influenced detection frequency under field conditions. Skim samples were excluded from the weekly schedule due to staffing constraints at this time. During the one-week intensive sampling periods, a single 3-day passive sampler was deployed on the same day three skim samples (each consisting of 2 1L samples) were collected, with skim samples obtained from different locations within the same waterbody.

In response to increased flavivirus activity in Victoria in January 2025, the February to March sampling strategy was expanded to increase sampling intensity and provide greater opportunity for flavivirus detection. A single sample type for each condition was obtained from three independent sites within the same waterbody where this sampling approach was undertaken, following the same alternating deployment and collection cadence described above for the early season. Separately from the planned longitudinal sampling campaigns, following notification of JEV at an infected Victorian piggery in 2025 (Victorian Government, 2025), an additional 42 passive samplers were opportunistically deployed for 7 days at three sites in the Strathbogie LGA.

All samples collected across this study were immediately transported on ice (or stored at 4 °C and shipped the next available day) to the Victorian Infectious Diseases Reference Laboratory (VIDRL) for molecular characterisation. Where possible, samples were processed and tested using VIDRL’s diagnostic RT-qPCR assays on the day of receipt. Where this was not possible, samples were stored at 4°C and processed the following day.

#### 2.1.3. Environmental sample processing

To enable detection of low abundance flavivirus nucleic acid in environmental water, both passive sampler membranes and surface skim samples were processed prior to molecular testing. For the 2 L surface skim samples from each location, a 400 mL homogenized sub-sample of the water from each of the two 1 L bottles were pooled to generate an 800 mL sample for downstream processing. Following centrifugation and addition of magnesium chloride to enhance virus adsorption to filtration membranes, viral material was concentrated using the adsorption-extraction (AE) method involving membrane filtration through a 0.45 µm mixed cellulose ester membrane (Akter et al., 2024). Membranes were then aseptically transferred to polypropylene tubes for bead-mill homogenization and nucleic acid extraction. For passive samplers, electrostatic membranes were removed by careful disassembly of the sampler housings, and one of the two membranes was aseptically transferred to polypropylene tubes for bead-mill homogenization and nucleic acid extraction alongside the skim sample membranes. The second passive sampler membrane was stored in a polypropylene tube at - 80°C. All extractions were performed in technical triplicates with each eluate extract pooled prior to downstream RT-PCR analysis. Detailed concentration, extraction and membrane processing procedures are provided in the Supplementary Methods.

### 2.2. Molecular detection

All processed environmental samples were tested for JEV and MVEV using diagnostic real-time reverse-transcription polymerase chain reaction (RT-qPCR) assays targeting the JEV non-structural protein 1 (NS1) and MVEV non-structural protein 5 (NS5) genomic regions, respectively (Martin et al., 2023). Each sample was tested in duplicate alongside positive and no-template controls. Prior to field deployment, assay performance and potential environmental matrix-associated RT-qPCR inhibition were assessed using flavivirus negative environmental water spiked with known concentrations of JEV and MVEV; negative environmental water was collected from a metropolitan waterway outside of the Victorian mosquito breeding season. This also served as the negative control group for the study. Both assays demonstrated acceptable analytical performance and successful recovery of viral nucleic acid across all simulated passive sampler deployment durations tested (24-hour, 3-day and 7-day), supporting their use for testing the environmental water samples collected in this study (Supplemental Fig. S1). Samples were classified as detected when amplification was observed in at least one RT-qPCR replicate within 45 cycles; samples showing no amplification within 45 cycles were classified as not detected. Consistent with the National Pathology Accreditation Advisory Council (NPAAC) recommendation for the use of supplementary molecular assays to improve diagnostic specificity (Australian Government, 2013), detections were considered confirmed when corroborated by an independent molecular assay. Comprehensive assay information, including primer and probe sequences, analytical validation experiments, and confirmatory molecular analyses, is provided in the Supplementary Methods.

### 2.3. Contextual surveillance datasets

To contextualise findings from environmental water surveillance, results were interpreted alongside data from established vector and clinical surveillance systems operating in Victoria. For each surveillance dataset, collection dates and associated data fields were standardised to epidemiological week. Vector surveillance data were obtained from the Victorian Department of Health’s Victorian Arbovirus Disease Control Program (VADCP) during the 2024–2025 surveillance season which spanned 12 November 2024 to 29 April 2025. Data included trap-level information on site coordinates, LGA, collection date, species-specific mosquito abundance counts, and detections for flaviviruses as previously described (Neville et al., 2025). Clinical surveillance data comprised human laboratory-confirmed and probable cases of JEV and MVEV infection meeting the laboratory case definition (Australian Centre for Disease Control, 2022), identified through molecular and serological testing undertaken at the Victorian Infectious Diseases Reference Laboratory (Lim et al., 2026). Where available, the estimated period of likely exposure was derived from routine epidemiological investigation. Environmental water detections were aligned with these complementary surveillance data by epidemiological week and geographic location at the LGA and trap coordinate level where available to examine spatial and temporal concordance between surveillance streams. The timing of the earliest environmental water detections was compared descriptively with the timing of detections from established surveillance systems. These comparisons were intended to provide epidemiological context for environmental water signals rather than to estimate the relative sensitivity or predictive performance of individual surveillance systems.

### 2.4. Statistical analysis

All analyses and data visualisation were performed in GraphPad Prism (version 11.0.0). Statistical significance tests for analytical spiking experiments were performed using a two-way Analysis of Variance (ANOVA) mixed-effects model with Geisser-Greenhouse correction and a Tukey’s correction for multiple comparisons. Exploratory comparisons of flavivirus detection frequencies between environmental water sampling methods were conducted using aggregated detection data from Collection 2 (Table 1). Results for JEV and MVEV comparisons included weekly matched samples from 24-hour passive samplers, 7-day passive samplers, and skim samples, as well as single-week matched samples from 3-day passive samplers and skim samples. These analyses were exploratory in nature, and the study was not designed or statistically powered to demonstrate superiority or equivalence between sampling methods. Complementary vector and clinical surveillance data were temporally aligned with environmental water results using epidemiological week as the common unit of analysis.

**Table 1.**
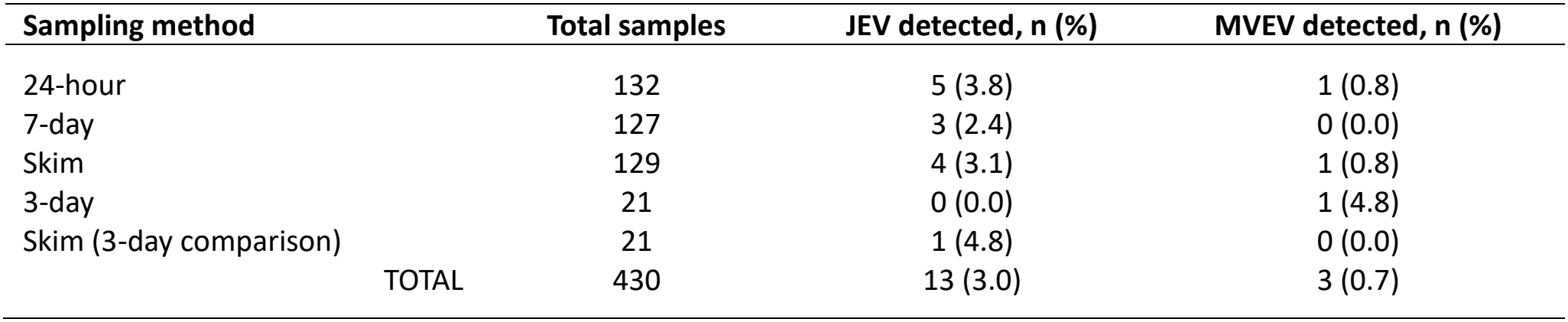
Frequency of Japanese Encephalitis Virus (JEV) and Murray Valley Encephalitis Virus (MVEV) detections across sampling methods from the February and March 2025 sampling period.

| **Sampling method** | **Total samples** | **JEV detected, n (%)** | **MVEV detected, n (%)** |
|---|---|---|---|
| 24-hour | 132 | 5 (3.8) | 1 (0.8) |
| 7-day | 127 | 3 (2.4) | 0 (0.0) |
| Skim | 129 | 4 (3.1) | 1 (0.8) |
| 3-day | 21 | 0 (0.0) | 1 (4.8) |
| Skim (3-day comparison) | 21 | 1 (4.8) | 0 (0.0) |
| TOTAL | 430 | 13 (3.0) | 3 (0.7) |

### 2.5. Ethical declaration

Environmental water sampling did not involve human participants and therefore did not require human research ethics approval. However, laboratory-confirmed and probable human cases of Japanese encephalitis virus (JEV) and Murray Valley encephalitis virus (MVEV) were included as complementary surveillance data. The clinical data used in this study is included within the scope of ethical approval by the Royal Melbourne Hospital Human Research and Ethics Committee (HREC/89092/MH-2022).

## 3. RESULTS

### 3.1 Environmental sampling and analytical performance

Diagnostic RT-PCR assays used for the environmental detection of JEV and MVEV demonstrated recovery of viral nucleic acid from spiked environmental water samples (see Supplementary Materials; Fig. S1). Laboratory spiking experiments demonstrated recovery of JEV and MVEV nucleic acid from environmental water following simulated passive sampling periods of 24 hours, 3 days and 7 days. JEV showed minimal evidence of matrix-associated inhibition, whereas MVEV showed greater variability in recovery and some evidence of inhibition. Mean Cq values for JEV positive controls across all runs for field-collected environmental water samples were 27.3 (± 1.1 SD) and were 26.4 (± 1.7 SD) for the MVEV positive controls (data not shown), which were within acceptable variance parameters respectively (see Supplementary Methods and Results).

Across the two sampling campaigns, 537 water samples were collected and analysed, comprising 107 samples from November-December 2024 and 430 samples from February-March 2025. Samples included passive samplers deployed for 24 hours, 3 days or 7 days and surface water skim samples, with sampling intensity increased during the February–March campaign as described above.

### 3.2 Detection of JEV and MVEV in environmental water

Across the sampling campaigns, 23 of 537 samples (4.3%) showed detections of JEV NS1 amplification by RT-qPCR across six LGAs (Fig. 2A) with Cq values ranging from 34.5 to 44.9 (319.3-0.3 GC/mL). Four samples (0.7%) yielded MVEV detections by NS5 RT-qPCR across four LGAs (Cq values between 40.5 - 45; ∼1.3 - 0.6 GC/mL). During November-December 2024, all JEV signals were detected from passive samplers. Skim samples were less frequently collected during this campaign (n = 21) than passive samplers (n = 86). In contrast, during February-March 2025, JEV signals were observed in both passive and skim samples, with 38.5% of signals obtained from 24-hour passive samplers, 38.5% from skim samples and 23% from 7-day passive samplers (Table 1).

**Figure 2.**
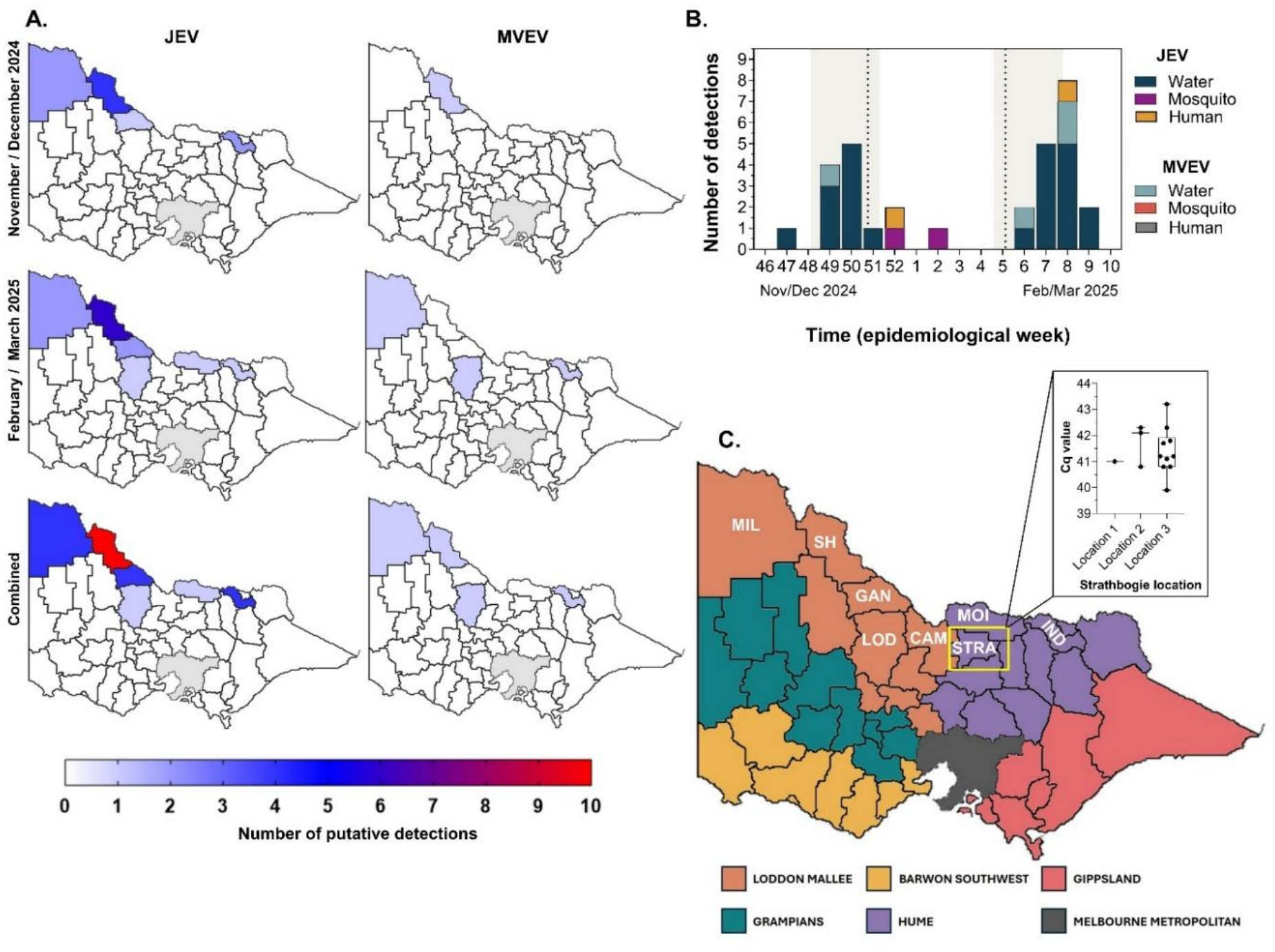
Geo-temporal alignment of environmental water-derived flavivirus signals with complementary surveillance data. A) Geographic distribution of Japanese encephalitis virus (JEV) and Murray Valley encephalitis virus (MVEV) detections, including indeterminate results, in water samples collected across Victorian local government authorities (LGAs) during the November/December (Nov/Dec 2024) and February/March (Feb/Mar 2025) collections, and the combined study period. B) Temporal alignment by epidemiological week of collection for JEV and MVEV detections in complementary data sources: environmental water, mosquito surveillance detections and laboratory confirmed human cases. Light green shading indicates the estimated human exposure windows, and the dashed lines denote the mosquito season between water sampling dates. C) The named Victorian LGAs included for routine sampling are Mildura (MIL), Swan Hill (SH), Gannawarra (GAN), Loddon (LOD), Campaspe (CAM), Moira (MOI) and Indigo (IND) coloured by Victoria’s five regional areas (https://www.rdv.vic.gov.au/victorias-regions). The inset shows the semi-quantitative cycle threshold (Cq) values for JEV detections in water samples collected from an opportunistic deployment of 7-day passive samplers at three sites within the Strathbogie LGA (STRA, yellow box) following notification of an infected piggery.

None of the NS1 RT-qPCR positive samples amplified using the supplemental genotype IV–specific assay (Freddi et al., 2026). Attempts to resolve the 63-bp JEV NS1 amplicon by Sanger sequencing and Next Generation Sequencing methods were unsuccessful. A quarter (26.1%) of JEV detections were reproducible across repeat testing of the original nucleic acid extract (Table 2 and Table 3). Similarly, MVEV NS5 amplification could not be confirmed by either sequencing methodology, and none of the samples showed amplification during repeat testing.

**Table 2.**
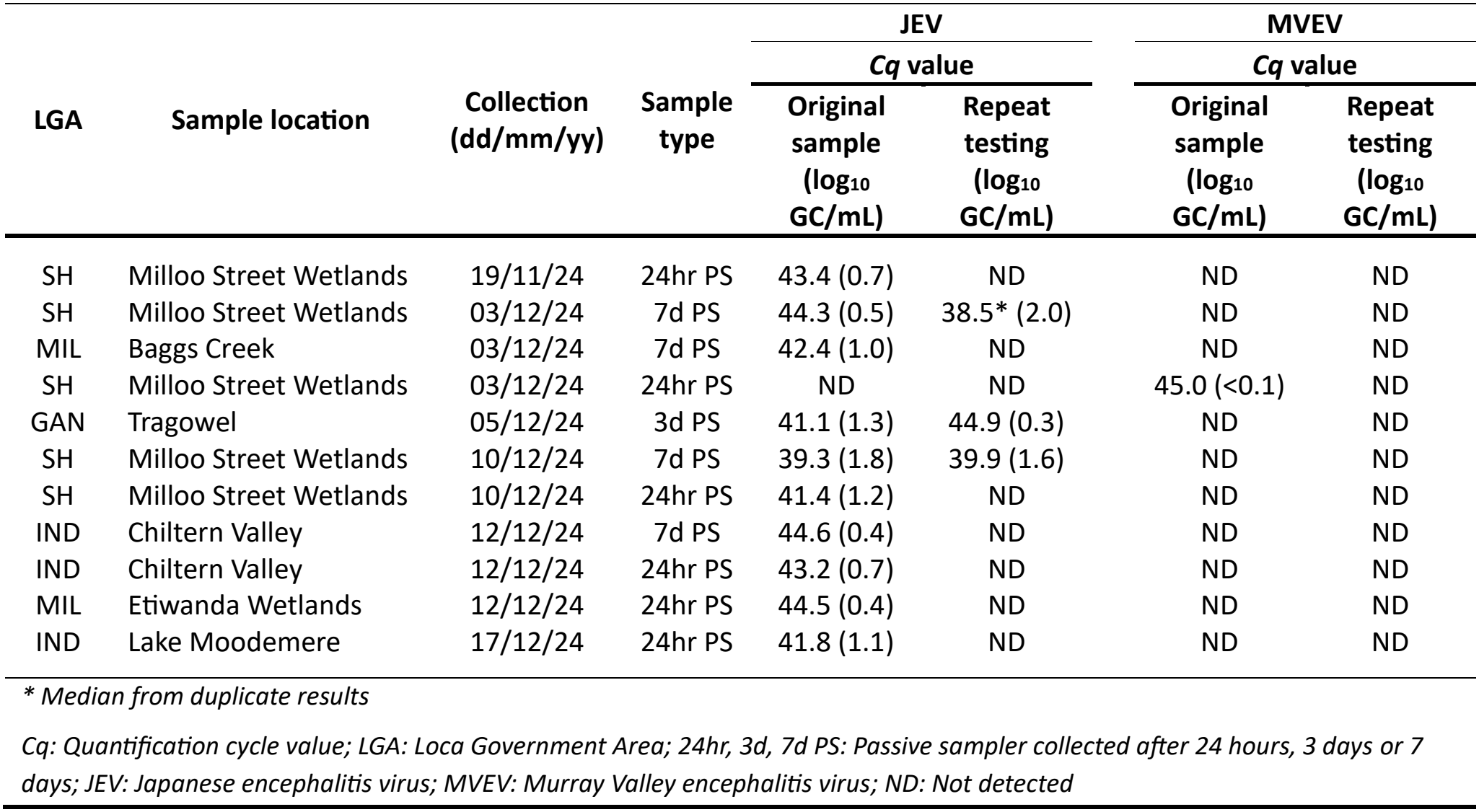
Summary of Japanese encephalitis virus (JEV) and Murray Valley encephalitis virus (MVEV) detections in water samples collected across the November and December 2024 sampling period.

| **LGA** | **Sample location** | **Collection (dd/mm/yy)** | **Sample type** | **JEV** |  | **MVEV** |  |
|  |  |  |  | ***Cq* value** |  | ***Cq* value** |  |
|  |  |  |  | **Original sample (log<sub>10</sub> GC/mL)** | **Repeat testing (log<sub>10</sub> GC/mL)** | **Original sample (log<sub>10</sub> GC/mL)** | **Repeat testing (log<sub>10</sub> GC/mL)** |
|---|---|---|---|---|---|---|---|
| SH | Milloo Street Wetlands | 19/11/24 | 24hr PS | 43.4 (0.7) | ND | ND | ND |
| SH | Milloo Street Wetlands | 03/12/24 | 7d PS | 44.3 (0.5) | 38.5* (2.0) | ND | ND |
| MIL | Baggs Creek | 03/12/24 | 7d PS | 42.4 (1.0) | ND | ND | ND |
| SH | Milloo Street Wetlands | 03/12/24 | 24hr PS | ND | ND | 45.0 (<0.1) | ND |
| GAN | Tragowel | 05/12/24 | 3d PS | 41.1 (1.3) | 44.9 (0.3) | ND | ND |
| SH | Milloo Street Wetlands | 10/12/24 | 7d PS | 39.3 (1.8) | 39.9 (1.6) | ND | ND |
| SH | Milloo Street Wetlands | 10/12/24 | 24hr PS | 41.4 (1.2) | ND | ND | ND |
| IND | Chiltern Valley | 12/12/24 | 7d PS | 44.6 (0.4) | ND | ND | ND |
| IND | Chiltern Valley | 12/12/24 | 24hr PS | 43.2 (0.7) | ND | ND | ND |
| MIL | Etiwanda Wetlands | 12/12/24 | 24hr PS | 44.5 (0.4) | ND | ND | ND |
| IND | Lake Moodemere | 17/12/24 | 24hr PS | 41.8 (1.1) | ND | ND | ND |

*\* Median from duplicate results*
*Cq: Quantification cycle value; LGA: Loca Government Area; 24hr, 3d, 7d PS: Passive sampler collected after 24 hours, 3 days or 7 days; JEV: Japanese encephalitis virus; MVEV: Murray Valley encephalitis virus; ND: Not detected*

**Table 3.** Summary of Japanese encephalitis virus (JEV) and Murray Valley encephalitis virus (MVEV) detections in water samples collected across the February and March 2025 sampling period.

| **LGA** | **Sample location** | **Collection (dd/mm/yy)** | **Sample type** | **JEV** |  | **MVEV** |  |
|  |  |  |  | ***Cq* value** |  | ***Cq* value** |  |
|  |  |  |  | **Original sample (log<sub>10</sub> GC/mL)** | **Repeat testing (log<sub>10</sub> GC/mL)** | **Original sample (log<sub>10</sub> GC/mL)** | **Repeat testing (log<sub>10</sub> GC/mL)** |
|---|---|---|---|---|---|---|---|
| IND | Chiltern Valley | 09/02/25 | 24hr PS | 43.2 (0.7) | ND | ND | ND |
| IND | Lake Moodemere | 09/02/25 | 24hr PS | ND | ND | 41.5 (0.8) | ND |
| SH | Lake Boga | 11/02/25 | 24hr PS | 44.9 (0.3) | ND | ND | ND |
| SH | Lake Boga | 11/02/25 | 7d PS | 42.3* (1.0) | 43.4* (0.7) | ND | ND |
| SH | Lake Boga | 11/02/25 | 7d PS | 43.2 (0.7) | ND | ND | ND |
| SH | Milloo Street Wetlands | 11/02/25 | 24hr PS | 43.3 (0.7) | ND | ND | ND |
| GAN | Black Swamp | 12/02/25 | 24hr PS | 40.3 (1.5) | ND | ND | ND |
| MOI | Kinniards Wetlands | 18/02/25 | Skim | 34.5* (3.1) | 32.6* (3.5) | ND | ND |
| MIL | Etiwanda Wetlands | 18/02/25 | 24hr PS | 38.1 (2.1) | ND | ND | ND |
| MIL | Etiwanda Wetlands | 18/02/25 | 7d PS | 43.8 (0.6) | ND | ND | ND |
| LOD | Lake Boort | 18/02/25 | Skim | 34.7 (3.0) | 33.7 (3.3) | ND | ND |
| MIL | Baggs Creek | 18/02/25 | Skim | ND | ND | 40.5 (0.1) | ND |
| GAN | Reedy Lake | 19/02/25 | Skim | 36.2 (2.6) | ND | ND | ND |
| LOD | Lake Boort | 21/02/25 | 3d PS | ND | ND | 41.5 (<0.1) | ND |
| SH | Lake Boga | 26/02/25 | Skim | 40.3 (1.5) | ND | ND | ND |
| SH | Lake Boga | 26/02/25 | Skim | 44.0 (0.5) | ND | ND | ND |

*\* Median from duplicate results*
*Cq: Quantification cycle value; LGA: Loca Government Area; 24hr, 3d, 7d PS: Passive sampler collected after 24 hours, 3 days or 7 days; JEV: Japanese encephalitis virus; MVEV: Murray Valley encephalitis virus; ND: Not detected*

### 3.3 Spatial and temporal relationship with complementary surveillance

Environmental water detections were examined alongside complementary mosquito and human surveillance data by epidemiological week and geographic location (Fig. 2B-C). The earliest detection of JEV was observed in a water sample collected on 19 November 2024 (epidemiological week 47, Fig. 2B) at the Milloo Street Wetlands in the Swan Hill LGA (Fig. 2C). Subsequent JEV signals were identified in environmental water samples between 3 and 17 December 2024 (weeks 49 – 51) from Swan Hill (n = 3), Indigo (n = 3), Mildura (n = 2) and Gannawarra (n = 1) (Table 2). MVEV was also detected in a sample collected on 3 December 2024 from the Milloo Street Wetlands in Swan Hill. The first environmental signals for JEV and MVEV in 2025 were from separate water samples collected on 9 February 2025 (epidemiological week 6) from the Indigo LGA (Fig. 2B and Fig 2C). Further JEV signals were identified between 11 and 26 February 2025 in Swan Hill (n = 6), Mildura (n = 2), Gannawarra (n = 2), Loddon (n = 1) and Moira (n = 1) (Table 3). Additional indeterminate MVEV signals were identified in Moira on 18 February and Loddon on 21 February. No MVEV detections were identified in complementary surveillance data in Victoria during this period.

Total mosquito abundance in 2024-25 (n=13,847) was markedly lower than in 2023-24 (n=88,876), 2022-23 (n=407,063) and 2021-22 (n=84,036) (Table 4). Correspondingly, the abundance of major flavivirus vectors including *Cx. annulirostris* also declined substantially compared to 2022-23 and 2024-25 seasons (Table 4 and Supplementary Fig. S3). The first Victorian JEV-positive mosquito trap in the 2024-25 season was collected in Cobram, Moira LGA, approximately 5 weeks after the first environmental water signal (Fig. 2B-C). During the same period, JEV was detected in mosquito populations in NSW on 3 and 22 December, and MVEV seroconversion was reported in NSW sentinel chicken flocks from 5 and 18 December 2024 (New South Wales Health, 2024). A second JEV-positive mosquito trap was identified in Barmah, Moira LGA, in epidemiological week 2 of 2025 (Fig. 2B). These were the only two JEV-positive mosquito traps among the total of 13,847 mosquitoes trapped across the eight northern Victorian environmental water sampling LGA’s participating in this study across the 2024–2025 VADCP surveillance season.

**Table 4.** The abundance, trapping effort and average abundance of mosquitoes collected in participating LGAs each year from 2022-23 to 2024-25 and the number of flavivirus positive mosquito traps for each year.

| **Mosquito season** | **2021-2022** | **2022-23** | **2023-24** | **2024-25** |
|---|---|---|---|---|
| Total abundnace *Ae. sagax* | 13,811 | 8,291 | 1,514 | 18 |
| Total Abundance *Cx. annulirostris* | 39,239 | 136,352 | 70,207 | 5368 |
| Total abundance *Cx. australicus* | 5,362 | 57,448 | 2,044 | 2517 |
| Total abundance *Cx. quinquefasciatus* | 1,654 | 7,759 | 2,210 | 1817 |
| Total Abundance non-vector mosquitoes | 17,899 | 189,011 | 10,620 | 3637 |
| Total abundance - unidentified/damaged | 6,071 | 8,202 | 2,281 | 490 |
| **Total abundance** | **84,036** | **407,063** | **88,876** | **13,847** |
| Average abundance *Ae. sagax* per trap | 20 | 7 | 2 | 0 |
| Average abundance *Cx. annulirostris* per trap | 56 | 116 | 104 | 7 |
| Average abundance *Cx. australicus* per trap | 8 | 49 | 3 | 3 |
| Average abundance *Cx. quinquefasciatus* per trap | 2 | 7 | 3 | 2 |
| Average abundance non-vector mosquitoes | 26 | 161 | 16 | 5 |
| Average abundance - unidentified/damaged | 9 | 7 | 3 | 1 |
| **Number of traps set** | **701** | **1178** | **678** | **797** |
| **Average mosquito abundance per trap** | **120** | **346** | **131** | **17** |
| Number of JEV positive mosquito traps | 7 | 0 | 0 | 2 |
| Number of MVEV positive mosquito traps | 0 | 50 | 0 | 0 |
| Number of KUN positive mosquito traps | 0 | 9 | 0 | 0 |
| Total flavivirus positive mosquito traps* | 7 | 59 | 0 | 2 |

*\* Alphaviruses are also tested within the VADCP and were detected in each year of the study, but data are excluded as not applicable to the current study*
*Cx – Culex species; Ae – Aedes species; JEV – Japanese encephalitis virus; MVEV - Murray Valley encephalitis virus; KUNV – Kunjin strain (West Nile virus)*

A locally acquired human JEV infection in a resident from the Moira LGA was confirmed by laboratory testing in late December 2024 in the same epidemiological week as the first mosquito detection (Fig. 2B). Given the typical incubation period of 5 to 15 days (Pham et al., 2022), the estimated exposure period likely occurred during epidemiological weeks 50-51 with case epidemiology suggesting exposure near the Murray Riverina region of Victorian-New South Wales (NSW) border within Moira Shire. A second locally acquired human JEV case, in a resident of Campaspe LGA, was reported in epidemiological week 8, with estimated exposure in early February (Fig. 2B).

### 3.4 Opportunistic environmental sampling following notification of JEV in pigs

In early 2025, the first confirmed veterinary case of an infected pig was reported by the Victorian Department of Agriculture for the Goulburn Valley area (Hume region, Fig. 2C) (Victorian Government, 2025). An additional 42 passive samplers were opportunistically deployed for 7-days at three waterbodies within the Strathbogie LGA of the Goulburn Valley area. Of these, 34 samplers were retrieved for subsequent analysis. JEV NS1 amplification was detected in 14 of 34 (41.2%) recovered passive samplers, (Cq values 39.9-43.2; Table 5; Fig. 2C). Four samples produced amplification in both RT-qPCR replicates. No MVEV amplification was observed.

**Table 5.**
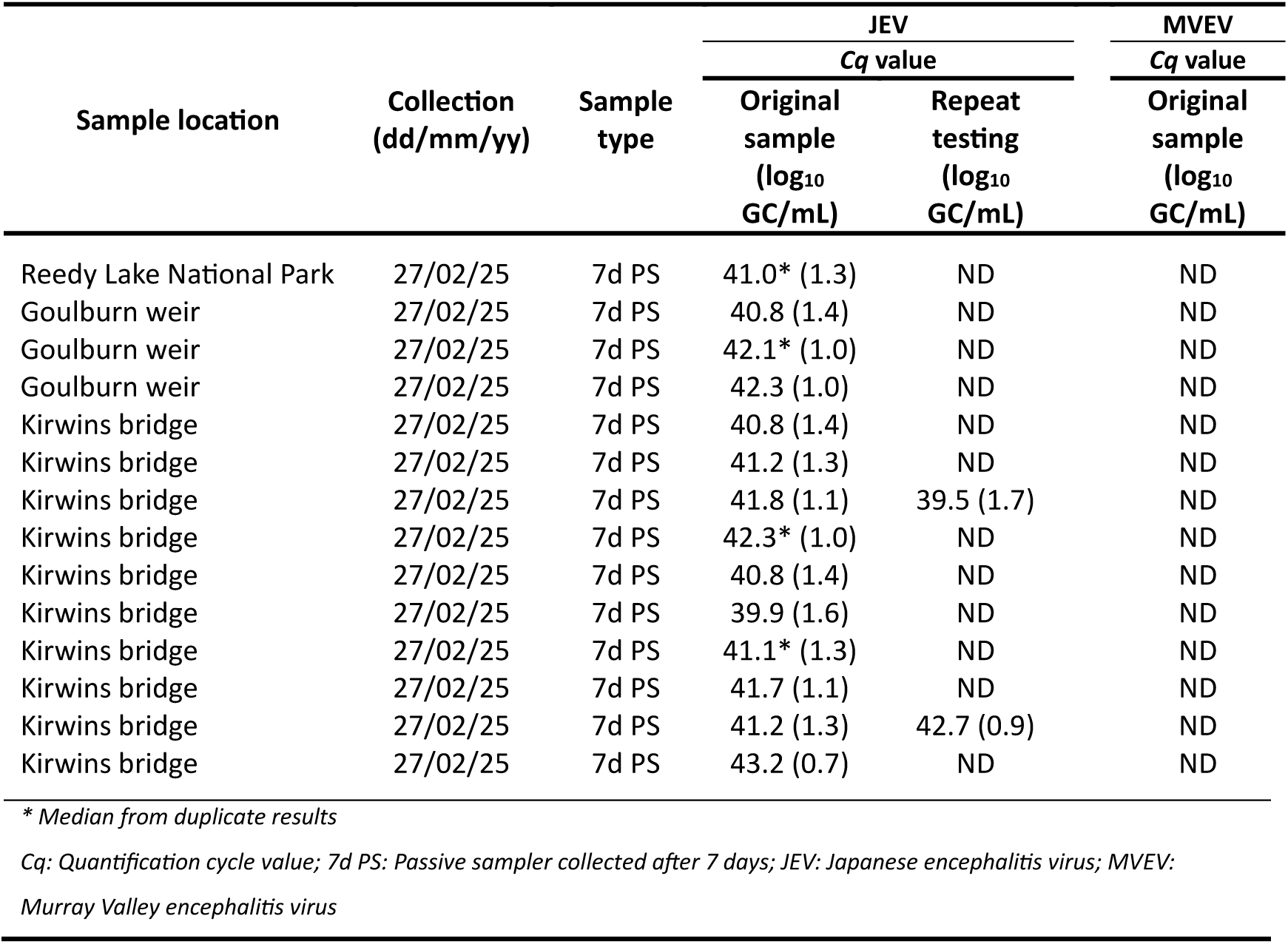
Summary of opportunistically deployed 7-day passive sampling for Japanese encephalitis virus (JEV) and Murray Valley encephalitis virus (MVEV) detection in the Strathbogie local government area (LGA) in response to an infected piggery. Sampling locations are deidentified for confidentiality purposes.

## 3. DISCUSSION

This pilot study provides preliminary proof-of-concept for the use of targeted environmental water sampling to identify molecular signals consistent with JEV activity during periods of independently documented virus circulation. The principal finding was not the frequency of detection, but the observed temporal and spatial relationships between environmental signals and complementary surveillance systems, including environmental signals before the first JEV-positive mosquito trap of the season and the first human case being recorded in Victoria. Subsequent environmental signals occurred before or concurrent with detections across complementary surveillance datasets, including human, entomological and animal surveillance. Collectively, these results highlight the potential value of environmental water sampling alongside established surveillance approaches within a contemporary integrated One Health surveillance framework.

The potential value of environmental water surveillance lies in its ability to complement existing surveillance systems by sampling a different component of the flavivirus transmission cycle. Flavivirus surveillance in Victoria relies primarily on PCR testing of mosquitoes collected through trapping programs, which is dependent on vector abundance and captures virus activity at a single point in a complex transmission system. Environmental water provides an alternative surveillance matrix that may integrate biological material deposited by multiple animal hosts over the sampling period and may therefore provide additional evidence of virus circulation when vector detections are sparse or virus circulation is occurring at very low levels. In addition, as both JEV and MVEV are not considered to be circulating in northern Victoria on an annual basis but rather seeded by host migratory patterns in response to significant rainfall events and/or flooding (Neville et al., 2025), any detection of these viruses is significant in providing early warning for the protection of public and animal health.

The first observed JEV signal in a water sample from our study preceded the first JEV-positive mosquito trap recorded in Victoria by five weeks, despite weekly mosquito surveillance throughout this period (Fig. 2B). During the 2024-25 season, vector abundance was low (Table 4 and Supplemental Fig. S3) compared with the previous season (Neville et al., 2025), yet more than 20 water samples yielded JEV NS1 RT-qPCR amplification, while only two positive mosquito traps were identified across the same sampling period. These findings highlight the potential value of integrating environmental water sampling with established surveillance systems, particularly during periods of reduced mosquito abundance. A parallel JEV surveillance study conducted in Victorian piggeries spanning a similar timeframe also reported independent detections of JEV nucleic acid in piggery effluent samples collected on 14 and 21 January 2025 (Ahmed et al., 2025). Although the study deidentified the included piggeries, these detections provide additional independent evidence of JEV circulation in Victoria at this time. Whilst MVEV detections were less frequent than JEV detections, the identification of MVEV nucleic acid in environmental water despite the absence of corresponding mosquito detections or reported human and veterinary cases highlights the potential surveillance value of this approach. Notably, these detections occurred during a period of MVEV activity identified through sentinel chicken surveillance in NSW, providing additional evidence that environmental water sampling may detect flavivirus circulation not captured by other local surveillance systems. The lower frequency of MVEV detections compared with JEV was not unexpected and likely reflects vertebrate host availability and the abundance and preferential feeding behaviours of the primary vector, *Cx. annulirostris* (Lima et al., 2025).

Several characteristics of environmental waterbodies make them a plausible and potentially practical matrix for complementary flavivirus surveillance. First, natural water bodies are shared resources for multiple animal species, including waterbirds and wild pigs, and provide breeding habitat for mosquito vectors, providing multiple potential routes for viral material to enter the aquatic environment. Historical challenge studies and mosquito feeding preferences (Kay, Hall, et al., 1985; Kay, Young, et al., 1985; Stephenson et al., 2019; van den Hurk et al., 2019) suggest that a range of Australian bird and mammalian species may be susceptible to flavivirus infection, although the contribution of these different native species to flavivirus maintenance and transmission remains poorly understood. Environmental water sampling may also offer operational advantages for geographically dispersed surveillance, or for responsive sampling due to other emerging indicators of virus activity. In this pilot, environmental samples could be collected by non-specialist personnel using relatively inexpensive field equipment, whereas mosquito surveillance requires specialised trapping equipment, repeated trap deployment and retrieval, and subsequent mosquito identification and processing.

Despite demonstrating promising spatial and temporal alignment with independent indicators of flavivirus activity, several limitations should be considered when interpreting these findings. Flavivirus viral loads in environmental water samples are typically low, with most JEV and MVEV detections occurring at high Cq values and frequently observed in only a single RT-qPCR replicate, creating challenges for independent confirmation. A quarter of JEV detections in environmental water yielded reamplification from extract by NS1 RT-qPCR, which suggests low level consistency of detection within select samples, but highlights stochastic reproducibility across low-viral load samples. Consequently, the inability to verify JEV NS1 and MVEV NS5 RT-qPCR detections using alternative molecular assays or sequencing approaches was not unexpected. Nevertheless, the spatial and temporal concordance of these low-level signals with independent evidence of flavivirus circulation provides important context to support their interpretation. These detections cannot determine the source or timing of viral deposition, nor do they indicate the presence of infectious virus. As a pilot study, sampling was intentionally targeted towards locations considered at elevated risk of flavivirus activity, and sampling intensity and methodologies varied between sampling periods in response to operational constraints and emerging epidemiological information. Additional sampling following notification of a JEV infected piggery was also event-triggered. Consequently, detection frequencies reflect the sampling undertaken within this study rather than the prevalence of flaviviruses across Victorian waterbodies. The relatively small number of detections limited the statistical power to enable comparisons between sampling approaches, so future studies should incorporate these comparisons into their design. Similarly, environmental water, mosquito, animal, and human surveillance systems differed in sampling intensity, geographic coverage, and the stage of the transmission cycle represented, meaning that observed temporal relationships should not be interpreted as direct comparisons of surveillance performance. Environmental factors, including fluctuating water levels, temperature, and desiccation, may also influence viral nucleic acid persistence and recovery, particularly when target concentrations are low.

These challenges provide clear priorities for further development of environmental water surveillance. Careful site selection and optimised sampling timeframes informed by local environmental knowledge may improve opportunities for detection, while alternative processing methods and target enrichment strategies should be explored to facilitate sequence confirmation in environmental water samples. These approaches may build on advances achieved in wastewater surveillance, where similar challenges, including fluctuating water levels, assay inhibition, and low target abundance have been successfully managed. Although this pilot was not designed to identify an optimal sampling method, JEV RT-qPCR signals were observed using both short-duration passive samplers and surface skim samples, without a clear pattern favouring longer passive-sampler deployment. Notably, several of the lowest Cq values were obtained from skim samples once this approach was more extensively implemented during the later sampling campaign. Further prospective evaluation across multiple mosquito seasons should therefore examine sampling method, detection frequency, reproducibility and operational requirements, as well as the environmental conditions under which water-based surveillance provides the greatest complementary value.

## 5. CONCLUSION

Environmental water sampling identified RT-qPCR signals consistent with JEV and MVEV activity during the 2024–2025 Victorian mosquito season, with JEV signals occurring before or concurrent with detections in complementary surveillance systems. Although these low-level signals could not be independently confirmed, their spatial and temporal relationships with established entomological, animal and human surveillance data highlight the potential of environmental water sampling as a complementary component of integrated One Health arbovirus surveillance, particularly when mosquito populations are reduced.

## Supporting information

Supplemental methods and results

## CRediT Authorship Contribution

**Mitchell Batty:** Formal analysis, Data curation, Writing – original draft, Writing-review & editing, Conceptualization, Visualization, Funding acquisition, Project administration, Methodology, Investigation. **Rachel Evans:** Writing-review & editing, Data curation, Project administration, Methodology, Investigation. **Helen Lescecen:** Writing-review & editing, Data curation, Project administration, Methodology, Investigation. **Macy Chirambo** Writing-review & editing, Data curation, Project administration, Methodology, Investigation. **Xin Fang:** Writing-review & editing, Data curation, Project administration. **Kathryn McNamara**: Writing-review & editing. **Nyil Khwaja:** Writing-review & editing, Project administration, Data curation, Methodology, Investigation. **Harriet V.J. Kulich:** Writing-review & editing, Project administration, Data curation, Methodology, Investigation. **Thomas Tran:** Writing-review & editing, Methodology, Investigation, Project administration, Supervision. **Sultan Asad:** Data curation, Writing-review & editing, Methodology, Investigation. **Yano Yoga:** Data curation, Writing-review & editing, Methodology, Investigation. **Kathy Jackson:** Writing-review & editing, Project administration, Supervision, Conceptualization. **Nectaria Tzimourtas:** Writing-review & editing, Funding acquisition. **Christian McGrath:** Writing-review & editing, Funding acquisition. **Peter T Mee:** Writing-review & editing, Data curation, Project administration. **Chuan Kok Lim:** Writing-review & editing, Project administration, Supervision. **Peter J Neville:** Writing-review & editing, Data curation, Funding acquisition, Project Administration, Methodology, Conceptualization, Investigation.

## DATA AVAILABILITY STATEMENT

Data collected from the wastewater study is accessible to scientific communities upon request to the corresponding author.

## ACKNOWLEDGEMENT

The authors acknowledge the funding and mosquito data contribution from The Victorian Department of Health. The authors are grateful for the contributions from the Victorian councils (Gannawarra Shire Council, Indigo Shire Council, Mildura Rural City Council, Moira Shire, Strathbogie Shire Council, Swan Hill Rural City Council) involved in this study, the Arthur Rylah Institute and the Department of Health staff for support in coordination of environmental water collections and transportation. The authors acknowledge the data contribution from Agriculture Victoria for the 2024-2025 mosquito surveillance testing data. The authors would also like to acknowledge the technical assistance of the staff from the Victorian Infectious Diseases Reference Laboratory.

## DATA SHARING

Environmental water testing data is accessible to the scientific communities upon request to the corresponding author. Data sharing is subject to the conditions of a Data Sharing Agreement from the Victorian Infectious Diseases Reference Laboratory and a Data Request agreement with the Victorian Department of Health.

