## Supplemental methods and results for "From water to warning: A pilot environmental surveillance study for flaviviruses in Victoria, Australia"

#### Supplementary Methods and Results.

#### 1. METHODS.

##### *1.1. Passive sampler simulation for RT-qPCR inhibition Assessment.*

To evaluate RT-PCR inhibition in environmental water, defined quantities of culture-grown MVEV genotype 2 (G2) and γ-irradiated culture-grown JEV genotype IV (GIV) were spiked into flavivirus-negative water collected from a Melbourne metropolitan pond outside the Victorian mosquito breeding season and with no documented flavivirus activity. γ-irradiated JEV GIV was used to enable manipulation under biosafety level 2 (BSL-2) conditions, whereas live cell culture-derived MVEV G2 was used without inactivation, as it can also be handled under BSL-2 conditions. Ten-fold serial dilutions were prepared to yield concentrations of 5.6-1.6 $\log_{10}$ genome copies/mL (log10 GC/mL) for JEV and 4.9–0.9 $\log_{10}$ GC/mL for MVEV. For each dilution, 5 mL of virus-spiked environmental water was applied to a sterile 47 mm, 0.45 µm cellulose nitrate membrane (Thermo Fisher Scientific, 1140647ACN) housed in a 50 mL Falcon® conical tube (Thermo Fisher Scientific, 352070). Membranes were agitated at room temperature (25 °C) to simulate 24-hour, 3-day, and 7-day passive sampling. Following incubation, membranes were aseptically transferred to individual 2 mL tubes containing 0.7 mm garnet beads (Revvity, 19-624) for bead-mill homogenization.

Homogenisation was performed by adding 800 µL of MagMAX™ lysis buffer to each tube, and samples processed using a FastPrep 24 instrument (MP Biomedicals) with three cycles at 6.5 m/s for 45 seconds. Tubes were briefly centrifuged, followed by the addition of 20 µL of Proteinase K. Samples were mixed and incubated at 60 °C for 20 minutes. Following incubation, tubes were centrifuged at 14,000 × g for 2 minutes, and viral RNA was extracted from 400 µL of the resulting digested supernatant. For bead mill homogenisation, 800 µL of MagMAX™ lysis buffer was added to each tube, and samples were processed in a FastPrep 24 instrument (MP Biomedicals) using three cycles at 6.5 m/s for 45 seconds. Tubes were briefly centrifuged, followed by the addition of 20 µL of Proteinase K. Samples were mixed and incubated at 60 °C for 20 minutes then centrifuged at 14,000 × g for 2 minutes. Viral RNA was eluted from 400 µL of nucleic acid extract into a final volume of 100 µL using the KingFisher Apex platform (Thermo Fisher Scientific) according to the manufacturer’s instructions. RT-qPCR testing and absolute quantification by digital PCR were then performed as described below in Molecular detection, target quantification and interpretation. Quantitative cycle (Cq) values from spiked environmental water samples were compared with standard curves generated in both environmental water and viral transport medium (VTM). Differences between observed and expected viral concentrations were calculated to assess assay-specific RT-PCR inhibition ($\Delta\log_{10}$ GC/mL). Irradiated JEV GIV and MVEV G2 were also used to generate positive control material for RT-PCR assays. Each membrane extract was tested in triplicate, with triplicate membranes prepared for each incubation condition.

#### *1.2. Collection of environmental water.*

Two field sampling campaigns were undertaken during the 2024–2025 mosquito breeding season, which spans from October to the following April: Collection 1 (18 November to 18 December 2024; early season) and Collection 2 (3 February to 4 March 2025; mid–late season). Water samples for flavivirus detection were obtained using passive samplers and two litres (L) of surface skim water samples. Passive samplers were attached in a fixed position (for example a tree, bridge or a stake in the ground positioned near the water’s edge of the sampling site) and deployed in the water for the specified duration described below. For skim sampling, each collection consisted of two 1L plastic storage bottles (Corning® Easy Grip; Sigma-Aldrich) with water collected by skimming each bottle along the surface. All sampling materials and protocols were provided to local councils and the Arthur Rylah Institute (ARI) prior to each collection period. During Collection 1, local councils deployed a single 24-hour passive sampler and a single 7-day passive sampler at each site to minimise disruption to other surveillance obligations, alternating deployment weekly (i.e., collect the 24-hour sampler and deploy the 7-day sampler, and vice versa); no skim samples were collected during this period due to staffing constraints. ARI deployed one 3-day passive sampler per site and collected three skim samples from each sampling location, selected for logistical reasons to fit into a single intensive sampling week. In response to emerging flavivirus activity across Australia, the study design for Collection 2 was revised to include triplicate sample collections for all sample types, including skim samples, from all study locations for both local councils and ARI. An additional 42 passive samplers were opportunistically deployed at three separate collection locations in response to a JEV infected piggery notification at a Victorian farm in 2025. For logistical reasons, these were deployed for 7 days. All samples obtained from distinct points within each sampling location were processed independently. Following collection, all samples were transported on ice to VIDRL via courier or held at 4 °C until shipment on the next available day.

#### *1.3. Virus concentration and membrane processing of environmental water samples.*

Environmental water samples were processed as follows. For passive samplers, membranes were removed by careful disassembly of the sampler housings, aseptically transferred to 2 mL polypropylene tubes, and processed individually by bead-mill homogenization and nucleic acid extraction as described above. Post-extraction, eluates were pooled for downstream RT-PCR analysis. For surface skim samples, each 1 L bottle was briefly mixed by inversion, and 400 mL from each bottle was combined to produce an 800 mL composite sample. The composite was centrifuged at 3,200 × g for 45 min, after which magnesium chloride was added to the supernatant to a final concentration of 25 mM to enhance viral adsorption. The mixture was homogenized by inversion and vacuum filtered through a MicroCheck beverage cup microfunnel (Cytiva, 4761ME) onto a 47 mm mixed cellulose ester membrane with 0.45 µm pore size using the adsorption–extraction (AE) method [1] modified for bead-mill homogenization as described above in section 1.1. above. Membranes were then aseptically transferred to polypropylene tubes for bead-mill homogenization and nucleic acid extraction. All processed samples were tested for JEV and MVEV by RT-PCR as described below.

#### *1.4. Molecular detection, target quantification and interpretation.*

For detection of JEV, we used our diagnostic test which is a modified JEV assay targeting a sequence region of the non-structural protein 1 (*NS1*) which incorporates a modification to the reverse primer from the original design to enable universal detection of all recognised JEV genotypes [2], including the genotype IV strain associated with the 2022 outbreak [3]. For MVEV, we again used our diagnostic test which is a primer and probe combination targeting a sequence region of the non-structural protein 5 (*NS5*). Assays were prepared in 20 µL reaction volumes containing 5 µL of RNA template and 5 µL of TaqMan™ Fast Virus 1-Step Master Mix (Thermo Fisher Scientific, Cat No. 4444432). For the modified JEV *NS1* assay (modifications underlined), final primer concentrations were 500 nM for the forward (5’$_{3588}$-GCCACCCAGGAGGTCCTT-$_{3605}$3’) and reverse (5’$_{3633}$- CCCCAAAACCGCAGGAA$\underline{\text{Y}}$-$_{3650}$3’) primers and 250 nM for the hydrolysis probe (6FAM$_{3608}$-CAAGAGGTGGACGGCC-$_{3623}$MGBNFQ). For the MVEV *NS5* assay, reactions contained 900 nM of both the forward (5’-CAGGCCAGCCGGTTAGG-3’) and reverse (5’-GGTTCTGGGAGGCTTTCC-3’) primers and 200 nM of the hydrolysis probe (6FAM-CCAACCCCAGGAGGA-MGBNFQ). The amplified products for JEV NS1 and MVEV NS5 are 63 bp and 116 bp respectively. All RT-qPCR reactions were performed in duplicate. Each JEV and MVEV run included duplicate positive controls and duplicate no-template controls. Runs were considered valid when positive control Cq values fell within 27 ± 2 SD for JEV and 25 ± 2 SD for MVEV, with no amplification observed in no-template controls. All RT-qPCR assays were performed on an ABI 7500 real-time PCR system

(Applied Biosystems) using the following cycling conditions: 5 min at 50 °C, 20 s at 95 °C, followed by 45 cycles of 3 s at 95 °C and 30 s at 60 °C. Samples were classified as detected when amplification was observed in at least one RT-qPCR replicate within 45 cycles; samples showing no amplification within 45 cycles were classified as not detected. For any JEV detected samples, a GIV-specific assay was also used, following published conditions [4]. Absolute quantification of JEV and MVEV in spiked environmental samples and isolate extracts for preparing standard curves were performed using the QIAcuity Four Digital PCR System (Qiagen) with 8.5k-partition 96-well nanoplates (Cat No. 250021) and the OneStep Advanced Probe Kit (Cat No. 250131), according to the manufacturer’s instructions and using primers described above.

#### *1.5. Vector and Clinical Surveillance.*

##### *1.5.1. Clinical surveillance.*

Clinical diagnosis of JEV and MVEV follow the Public Health Laboratory Network (PHLN) flavivirus case definitions [5] and all samples were tested and confirmed at the Victorian Infectious Diseases Reference Laboratory (VIDRL). JEV diagnosis is performed using a combination of immunofluorescence (IFA) and defined-epitope blocking ELISA (DEB-ELISA) serological assays [6] either in isolation or in conjunction with the diagnostic RT-qPCR assay described in section 1.5 above or a pan-flavivirus gel-based PCR assay (not included in this study). Diagnosis of MVEV follows a similar testing algorithm as JEV, but using only a DEB-ELISA developed at VIDRL (not included in this study) either in isolation or in conjunction with the diagnostic RT-qPCR assay described above or a pan-flavivirus gel-based PCR assay. All JEV and MVEV laboratory-confirmed and probable cases notified to the Department of Health between 4 November 204 and 4 March 2025 (corresponding to the study period) were included in the analysis. A formal data request was made to the Department of Health for access to human case data including date of notification, date of onset, location (Local Government Authority), and disease (JEV or MVEV). The data request was approved by the Department’s Data and Publication Review Committee on 29 June 2026.

##### *1.5.2. Vector surveillance.*

Mosquito surveillance data for JEV and MVEV were provided by the Victorian Arbovirus Disease Control Program (VADCP). Mosquitoes were collected using Encephalitis Virus Surveillance carbon dioxide (EVS $CO_2$) light traps baited with dry ice pellets, as previously described [7]. Following morphological identification [8] and counting of trapped mosquitoes, pools of up to 1,000 mosquitoes per trap were homogenised and RNA extracted using the MagMAX Viral RNA Isolation Kit (Applied

Biosystems) on a KingFisher extraction platform (Thermo Fisher Scientific). Mosquito RNA extracts were screened for JEV, MVEV, and other arboviruses using single-plex RT-PCR with the AgPath-ID One-Step RT-PCR Reagents. Positive detections were further confirmed by repeat RT-PCR and sequencing.

##### *1.6. Attempted sequence-confirmation of flavivirus PCR amplicons.*

For Sanger-based sequencing, conventional pan-Flavivirus PCR amplified products were used to attempt to verify the presence of JEV and MVEV. Because of the low abundance of JEV and MVE in wastewater samples, each sample reaction was prepared in quadruplicate to get achieve a higher yield of amplicon. Briefly, PCR products were pooled and concentrated with Genomic DNA clean and concentrator kit (Zymogen) to a final elute volume of 10ul and run on an agarose gel. The PCR amplicons were compared to the positive control and bands with correct molecular weight were gel excised and extracted using FavorPrepTM GEL/PCR Purification Kit (FAVORGEN). The PCR product sequencing was performed using the ABI Prism Big Dye Terminator Cycle Sequencing Ready Reaction Kit. Resultant sequence was subjected to GenBank Basic Local Alignment Tool (BLAST), (http://www.ncbi.nlm.nih.gov/Blast), for alignment to available JEV genome sequences.

For pan-flavivirus hybridisation and capture sequencing, RNA was purified from total nucleic acids derived from passive samplers using the Zymo RNA Clean and Concentrator kit with DNAse1 digestion. Total RNA was assayed for presence of Japanese Encephalitis Virus (JEV) and Murray Valley Encephalitis virus using an Agilent SureSelect Pan-flavivirus hybridisation and capture oligonucleotide panel. Whole genome sequencing library prep and hybridisation/capture was performed using the Agilent Magnis robotics system prior to sequencing on an Illumina iSeq 100. Resultant sequencing reads were assessed for the presence of Japanese Encephalitis Virus through read mapping to a database of 400+ JEV genomes in addition to assessment using the OneCodex platform. Raw reads were processed using Geneious Prime v2023; briefly paired end Illumina data was filtered (quality > Q30, length >80bp) followed by mapping using BWA-MEM19 to GII20 and Australian GIV (MT253731.1). Viral genome discovery analysis was performed as previously described [9].

#### **2. RESULTS.**

##### *2.1. Analytical performance of diagnostic assays for environmental testing for JEV and MVEV.*

JEV RT-PCR Cq values for 24-hour, 3-day, and 7-day simulated passive samplers corresponded to approximately 4.3 to 1.1, 5.0 to 0.9, and 4.4 to 1.1 log10 GC/mL, respectively (Supplemental Fig S1).

Median Δlog10 GC/mL values were 0.2 (-0.1 to 0.9), 0.5 (0.1 to 1.1), and 0.4 (0.0 to 0.8) across these timepoints, with most measurements falling within 1 log10 of expected VTM quantities (Supplemental Figure 1). RT-PCR efficiencies remained within acceptable limits (within 90%-110%, data not shown), indicating minimal inhibition from the environmental water matrix. For MVEV, Cq values reflected 5.7 to 2.8, 6.6 to 2.4, and 5.8 to 2.3 log10 GC/mL for 24-hour, 3-day, and 7-day samplers. Recoveries were consistently higher than expected, with median Δlog10 GC/mL values of -1.3 (-1.6 to -0.9), -1.0 (-1.3 to -0.7), and -0.8 (-1.1 to -0.7). The environmental water standard curve showed reduced amplification efficiency (<90%, data not shown) suggesting low level PCR inhibition, however because reliable detection was still achieved at concentrations as low as 2 log10 GC/mL, the assay was therefore retained for field application. For both JEV and MVEV, viral nucleic acid was able to be successfully recovered and amplified by RT-qPCR at 7 days post-inoculation in environmental water, suggesting stability at $25^{o}C$. Our analytical RT-qPCR assessment showed JEV recovery was close to expected levels across all sampler durations (<1 log10 GC/mL) with minimal PCR inhibition, while MVEV recoveries were consistently higher than expected, suggesting low level inhibition with reaction efficiency. Nevertheless, MVEV RT-qPCR sensitivity remained sufficient for field use.

#### *2.2. Mosquito trapping abundance over the 2024-25 vector surveillance season.*

A total of 13,866 mosquitoes comprising a total of 26 different species were collected throughout the 2024-25 surveillance season across eight local government authorities participating in the Victorian Arbovirus Disease Control Program (VADCP) within the environmental water study area (Supplemental Figure 3A). Throughout the mosquito surveillance season, an average of 20 to 50 mosquitoes were collected per trap per week over the entire study period. There was some variability in total abundance over consecutive trapping weeks.

Overall, *Culex annulirostris* was the dominant mosquito species comprising 5,368 individuals (38.7% of the total mosquito fauna) over the 2024-25 mosquito season across the study area. Taxonomically identified mosquito species not known to be vectors of JEV or MVEV comprised the second highest category of mosquitoes collected during the study period represented by 3637 individuals or 26.2% of the mosquito fauna, represented by 22 morphologically distinct mosquito species. *Cx. australicus* and *Cx. quinquefasciatus* comprised 18.2% and 13.1% of the total mosquito fauna respectively, while 3.5% of the mosquito fauna was unable to be identified due to handling damage, age, or loss of taxonomic features. Lastly, *Aedes sagax* comprised a very small portion of the mosquito fauna across northern Victorian mosquito trap locations (0.2%). During the early season (epidemiological weeks 46-1), *Cx.*

*annulirostris* increased in dominance of the overall mosquito fauna from 20-30% of the fauna to approximately 50% of the total mosquitoes collected during January and February 2025 (Supplemental Fig. 3A) after which their dominance declined substantially. *Cx. australicus* comprised 10-20% of the mosquito fauna at the start of the mosquito season and then maintained their population at approximately 10% of the mosquito fauna throughout most of the 2024-25 season, before increasing in abundance toward the end of the mosquito season comprising 30-50% of the overall species caught. *Cx. quinquefasciatus* only made up a small proportion of the mosquito fauna until week 11 of 2025 when their abundance started to increase across successive weeks reaching approximately 40-60% of weekly mosquito collections. *Ae. sagax* was rarely collected throughout the 2024-25 mosquito season (Supplemental Fig. 3B). Non-vector mosquitoes made up approximately 50% of the mosquito fauna at the start of the mosquito season, then declined to 20-30% of the fauna over the peak summer period (December-January).

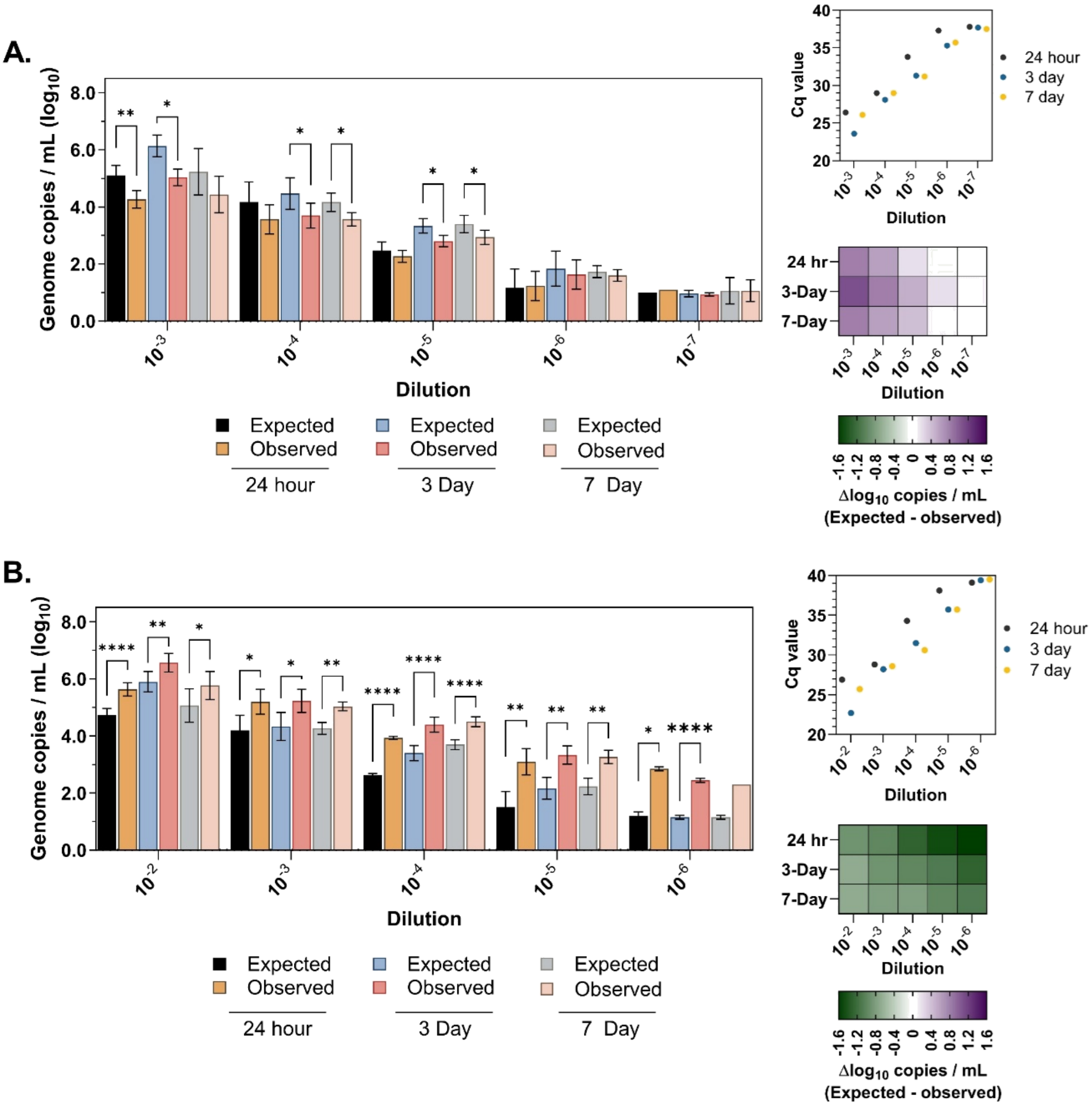


**Supplemental Fig. 1. Analytical evaluation of relative assay inhibition.** Assay inhibition was assessed by comparing observed and expected analytical performance of diagnostic RT-qPCR assays for A) Japanese encephalitis virus (JEV) and B) Murray Valley encephalitis virus (MVEV). The left inserts depict quantification values of virus recovered from serial dilutions incubated with simulated passive sampler membranes in environmental water for 24 hours, 3 days and 7 days. The top right inserts depict the quantification cycle (Cq) threshold for virus recovered from simulated passive sampler membranes used for quantification. The bottom right inserts depict the difference observed (delta $\log_{10}$ copies/mL) between virus quantification in environmental water compared to expected values using standard virus transport media.

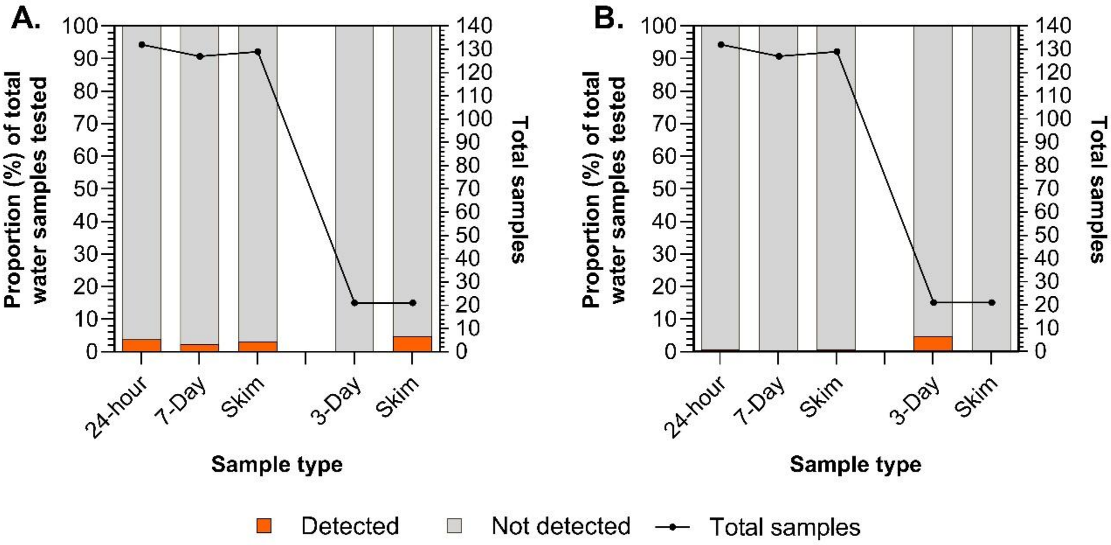


**Supplemental Fig. S2. Comparison of performance of environmental water collection types.** The proportion of nucleic acid signals observed in environmental water samples collected across the study for A) JEV and B) MVEV. Samples were collected using large volume surface skim samples (skim) and time-integrated passive samplers deployed for 24-hours, 3-days or 7-days. The orange bars depict the proportion (%) of samples where JEV or MVEV nucleic acid was detected, the grey bars depict the % of samples not detected and the black spots with connected line depict the total number of samples collected for each sample type.

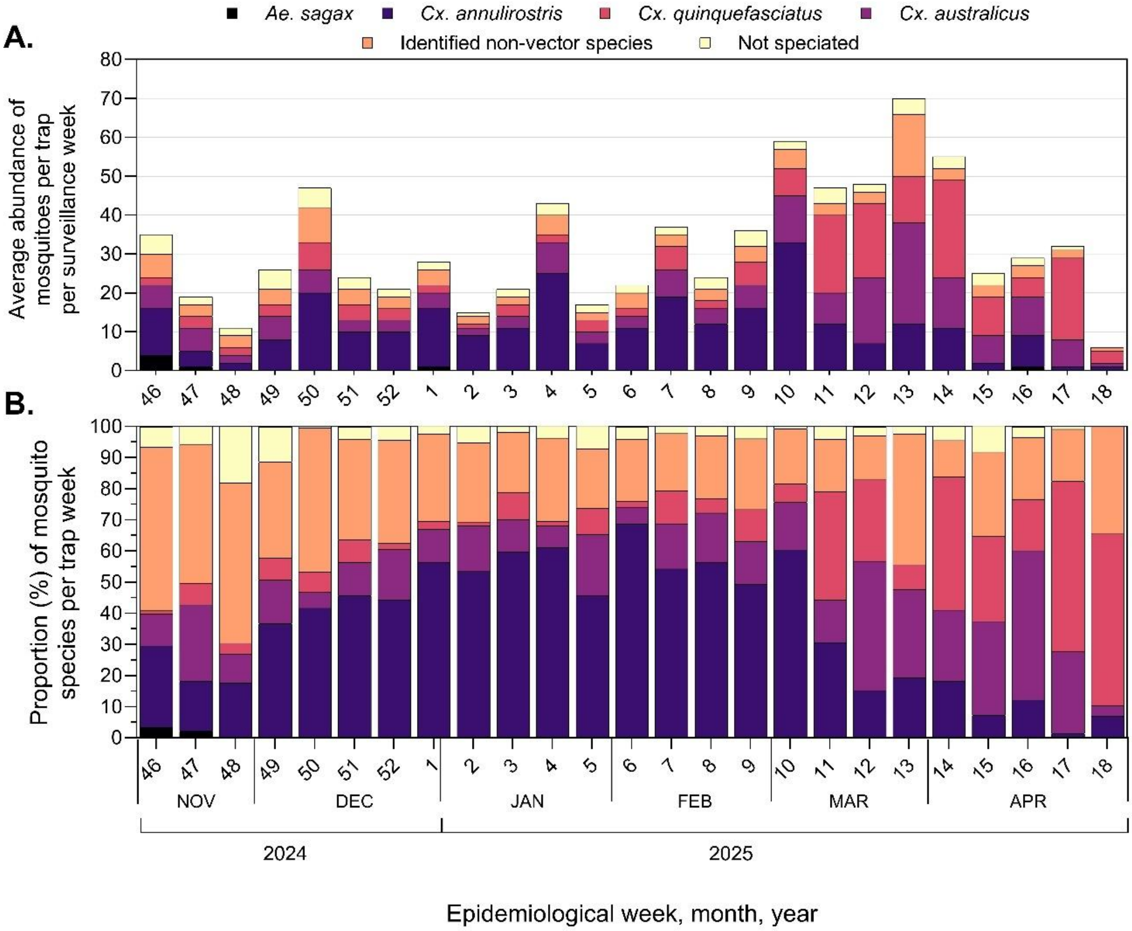


**Supplemental Fig. S3. The average abundance and species composition of trapped mosquitoes during the 2024-2025 mosquito season.** The average abundance (A) and proportion (B) of mosquito species identified per trap per testing week from eight local government areas (LGAs) in the Northeast to Northwest of Victoria. Mosquito species are coloured according to identified species confirmed or implicated as a vector for JEV and MVEV or identified as a species currently unknown to transmit these diseases. Where morphological identification could not be made (e.g., due to damaged or missing taxonomic features) these were grouped as Not speciated.

***Supplemental Table 1. Sampling locations maintained across collection 1 (November and December 2024) and collection 2 (February and March 2025) for local councils and the Arthur Rylah Institute. Alternate sites are also provided.***

| Local Government Area | Sampling location | Collection # | Responsible collector |
| --- | --- | --- | --- |
| Mildura | Baggs Creek | 1 & 2 | Local Council |
| Gannawarra | Black Swamp* | 2 | Local Council |
| Indigo | Chiltern Valley | 1 & 2 | Local Council |
| Mildura | Etiwanda Wetlands Pond 3 | 1 & 2 | Local Council |
| Campaspe | Gunbower Creek | 1 & 2 | Arthur Rylah Institute |
| Moira | Kinniards Wetlands | 1 & 2 | Local Council |
| Campaspe | Kow Swamp | 1 & 2 | Arthur Rylah Institute |
| Gannawarra | Lake Bael Bael * | 2 | Arthur Rylah Institute |
| Swan Hill | Lake Boga | 1 & 2 | Local Council |
| Loddon | Lake Boort | 1 & 2 | Arthur Rylah Institute |
| Loddon | Lake Leaghur | 1 & 2 | Arthur Rylah Institute |
| Gannawarra | Little Lake Meran | 1 & 2 | Arthur Rylah Institute |
| Indigo | Lake Moodemere | 1 & 2 | Local Council |
| Gannawarra | Macorna Chanel | 1 & 2 | Arthur Rylah Institute |
| Swan Hill | Milloo Street Wetlands | 1 & 2 | Local Council |
| Gannawarra | Reedy Lagoon Gunbarer Island | 1 & 2 | Local Council |
| Gannawarra | Reedy Lake | 1 & 2 | Local Council |
| Moira | The Paddocks | 1 & 2 | Local Council |
| Gannawarra | Tragowel Swamp | 1 | Arthur Rylah Institute |
| Strathbogie | Reedy Lake National Park [#] | 2 | Arthur Rylah Institute |
| Strathbogie | Kirwins Bridge [#] | 2 | Arthur Rylah Institute |
| Strathbogie | Goulburn Weir [#] | 2 | Arthur Rylah Institute |

** Alternate sampling site.*
[#] Opportunistic sampling location

### REFERENCES.

8. Russell, R.C., *A colour photo atlas of mosquitoes of southeastern Australia*. 1996.

9. Butel-Simoes, G., et al., *Optimising nucleic acid recovery from rapid antigen tests for whole genome sequencing of respiratory viruses.* Journal of Clinical Virology, 2024. 174: p. 105714.
